# Identifying tuberculosis in people with HIV in a low-incidence European setting: plasma CXCL11 and TRAIL as candidate biomarkers

**DOI:** 10.64898/2026.12.01.26368872

**Authors:** Roser Navarro-Soler, Samuel G. Huete, Sara Saiz-Baggetto, Mar Masiá, Ana del Amo-de Palacios, Rebeca Izquierdo, Álvaro González-Camuesco, Antoni A Campins, Federico García, Alejandro G García-Ruiz de Morales, Vicente Estrada, Jorge Díaz-Álvarez, Joaquim Peraire, Sergio Reus Bañuls, Arkaitz Imaz, Marta Montero-Alonso, Enrique Bernal-Morell, Santiago Moreno, Sergio Serrano-Villar, CoRIS cohort

**Affiliations:** Department of Infectious Diseases, Hospital Ramón y Cajal, IRYCIS, Madrid, Spain; CIBERINFEC, Carlos III Health Institute, Madrid, Spain; Department of Medicine, Universidad de Alcalá, Madrid, Spain; Department of Medicine. Universidad Antonio de Nebrija, Madrid, Spain; Infectious Diseases Unit, Hospital General Universitario de Elche, Universidad Miguel Hernández, FISABIO, Elche, Alicante, Spain.National Center for Epidemiology, Carlos III Health Institute, Madrid, Spain; Department of Internal Medicine–Infectious Diseases, Hospital Universitario Son Espases, Instituto de Investigación Sanitaria Illes Balears (IdISBa), Palma de Mallorca, Spain; Department of Microbiology, Hospital Universitario Clínico San Cecilio, Instituto de Investigación Biosanitaria ibs.GRANADA, Granada, Spain; Department of Internal Medicine/Infectious Diseases, Hospital Clínico San Carlos, Universidad Complutense de Madrid, Madrid, Spain; Department of Internal Medicine/Infectious Diseases, Hospital Clínico San Carlos, IdISSC, Universidad Complutense de Madrid, Madrid, Spain; Infection and Immunity Research Group (INIM), Hospital Universitari de Tarragona Joan XXIII, Institut de Recerca Biomèdica Catalunya Sud (IRB CatSud), Universitat Rovira i Virgili (URV), Tarragona, Spain; Infectious Diseases Unit, Hospital General Universitario Dr. Balmis, Alicante Institute for Health and Biomedical Research (ISABIAL), Department of Clinical Medicine, Miguel Hernández University, Alicante, Spain; HIV and STI Unit, Department of Infectious Diseases, Hospital Universitario de Bellvitge, Institut d’Investigació Biomèdica de Bellvitge (IDIBELL), L’Hospitalet de Llobregat, Barcelona, Spain; Infectious Diseases Unit, Department of Internal Medicine, Hospital Universitario y Politécnico La Fe, Valencia, Spain; Infectious Diseases Section, Department of Internal Medicine, Hospital Universitario Reina Sofía, Instituto Murciano de Investigación Biosanitaria (IMIB), Universidad de Murcia, Murcia, Spain

**Keywords:** tuberculosis, HIV, proteomics, inflammation, biomarkers

## Abstract

Current tools poorly predict tuberculosis in people with HIV on antiretroviral therapy. In a case–control study nested in the Spanish CoRIS cohort, plasma proteomics identified 20 inflammatory proteins, dominated by interferon-inducible chemokines and shared across prevalent and incident tuberculosis. CXCL11+TRAIL discriminated tuberculosis (AUC 0.77) and improved on clinical predictors.

## INTRODUCTION

Although sustained antiretroviral therapy (ART) reduces the risk of active tuberculosis (TB), people with HIV (PWH) on suppressive ART continue to develop TB at rates several-fold higher than the general population, and remains the leading cause of HIV-related death worldwide, with excess mortality that persists despite ART^1,2^. In low-incidence, high-income settings with near-universal ART coverage, this residual disease is increasingly concentrated in a small subset of individuals whose risk profile differs from that of advanced immunodeficiency^3,4^. Identifying these individuals before disease develops is therefore the central obstacle to further progress toward elimination.

CD4 count and HIV-RNA lose discriminatory value once ART restores immune function, and tests for TB infection have low positive predictive value for progression in PWH^5^. This has motivated the search for readily deployable host blood signatures that precede active TB^,6^. However, most of this evidence derives from HIV-negative or high-burden populations, and its relevance to ART-treated PWH is uncertain, as the chronic immune activation that persist despite viral suppression^7^ may both mimic and modify the host response to *M. tuberculosis*. Whether a plasma proteomic signature of TB is detectable in PWH in a low-incidence European setting, and whether it is shared from TB at HIV diagnosis to TB arising later under ART, remains unknown. In a nested case-control study within a nationwide Spanish cohort, we used a targeted inflammation panel to compare TB cases with matched controls and evaluate the discriminatory capacity of plasma proteins.

## METHODS

### Study design and participants

We conducted a nested case-control study within CoRIS, a nationwide prospective cohort that enrolls adults with newly diagnosed HIV before ART initiation across 53 centres in 16 Participating centres and investigators of the CoRIS Cohort. Spanish regions^18^. Seventy-nine participants contributed 83 plasma samples, as some had multiple longitudinal aliquots; each aliquot was analysed independently and classified by TB status, time to TB diagnosis from ART initiation, and ART exposure at collection, as immune reconstitution may alter inflammatory profiles. Cases (n=41) developed TB during follow-up: prevalent TB (n=23; sampled at TB diagnosis, before ART), incident TB pre-ART (n=13; sampled before ART and TB diagnosis), and incident TB post-ART (n=5; sampled after ART but before TB diagnosis). Controls (n=38) remained TB-free and were matched by propensity score, stratified by TB subgroup. Consistent with our previous analyses^4^, we defined prevalent TB as TB diagnosed from HIV diagnosis up to six months after ART initiation, and incident TB as TB diagnosed later.

### Biological samples and proteomic profiling

Plasma samples were obtained from the HIV BioBank (Spanish HIV/AIDS Research Network, Instituto de Salud Carlos III) under standardized protocols. Proteomic profiling used the Olink Inflammation panel, quantifying 92 proteins by Proximity Extension Assay, reported as Normalized Protein eXpression (NPX) on a log2 scale.

### Statistical analysis

Controls were selected by 1:1 nearest-neighbour propensity-score matching, stratified by TB subgroup, on covariates chosen a priori for their association with TB risk in PWH (Table S0); balance was assessed by standardized mean differences (<10% adequate). Proteins with >35% of samples below the limit of detection were excluded. Principal component analysis explored global variability, and component scores were related to clinical covariates using rank-based tests. Each protein was fitted with a linear mixed model adjusted for TB timing, ART exposure at sampling, sex, region of origin and HCV coinfection, with a random intercept per participant; proteins with FDR-adjusted p<0.05 for TB status were considered differentially expressed. Discrimination was assessed by logistic regression on NPX quartiles (Youden-index threshold; 95% CIs from 1,000 participant-level bootstraps), individually and in all pairs (N=190) and triplets (N=1,140), with optimism corrected by nested bootstrap. Incremental value was assessed by adding the best pair to the predictors of our published clinical model^4^, using logistic regression (Firth-penalized in incident cases) and likelihood-ratio tests. In incident cases, protein levels were related to days from sampling to TB diagnosis. All analyses used Stata version 18.1 (StataCorp, College Station, TX, USA) and R version 4.6.0. Foundation for Statistical Computing, Vienna, Austria).

### Ethical considerations

The study was approved by the Institutional Review Board of the Carlos III Health Institute and the Ethics Committee of Hospital Universitario Ramón y Cajal, Madrid; CoRIS was approved by the Research Ethics Committee of Hospital Gregorio Marañón. All participants provided written informed consent.

## RESULTS

### Study population

Proteomic analyses were performed on 83 plasma samples from 79 unique participants, all ART-naïve at cohort entry: 41 TB cases (23 prevalent, 13 incident sampled before ART and 5 incident sampled after ART initiation) and 38 matched TB-free controls. Mean age was 49.2 years (SD 11.8) and 65 participants (82%) were male; the main HIV transmission routes were MSM (44%) and heterosexual contact (43%). At baseline, 62% had a CD4 count below 200 cells/µL, 53% had HIV-RNA above 100,000 copies/mL. After matching, no significant differences remained between cases and controls in any baseline characteristic (Table S1)

### Exploratory proteomic structure

Sixteen proteins exceeding the 35% missingness threshold were excluded, leaving 76 for analysis. The first two principal components accounted for 31.8% and 13.1% of variance (Figure S1), with partial separation between cases and controls along PC1 but considerable overlap; PC1 was associated with ART exposure (p=0.012) and baseline HIV-RNA (p=0.036), but not with CD4 count, age, smoking or origin. Confidence ellipses of the four subgroups overlapped extensively (Figures S2–S3), and no outlier clusters or batch effects were observed.

### Differential protein expression

The adjusted model identified 20 proteins differentially expressed between cases and controls (FDR<0.05; Figure 1; Table S2), 18 upregulated in cases. The largest fold changes were seen for IFN-γ, CXCL11, CXCL10, CXCL9 and CDCP1 (all log2FC >1.0), followed by IL-10, MCP-3, CCL19 and TNF; only SCF and DNER were downregulated. Of these, only CXCL9 and CXCL10 were additionally associated with ART exposure at sampling (Figure S4). No protein differed between incident and prevalent TB, and no TB × timing interaction was detected (Figure S5).

**Figure 1.**
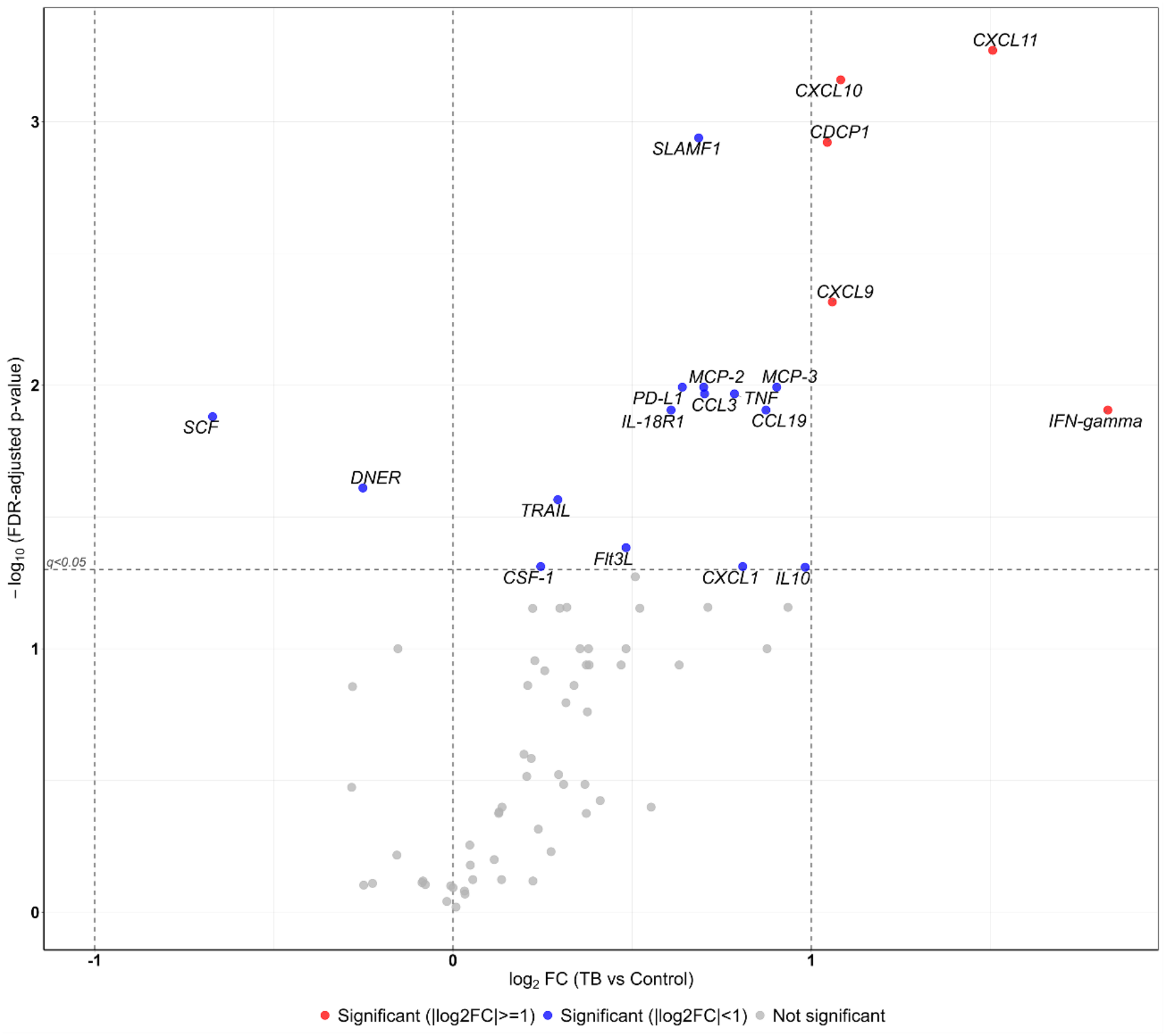
Differential plasma protein expression between TB cases and controls. Volcano plot of 76 Olink Inflammation proteins. The x-axis shows the log_2_fold-change (TB vs control) and the y-axis the −log_10_ FDR-adjusted p-value for the TB term of a linear mixed model adjusted for TB timing, ART status, sex, region of origin and HCV coinfection, with a random intercept per participant. The horizontal dashed line marks FDR = 0.05; vertical dashed lines mark log_2_FC of −1, 0 and +1. Twenty proteins were differentially expressed (labeled): 18 upregulated and 2 (SCF, DNER) downregulated in TB cases. Red points indicate significant proteins with |log_2_FC| ≥ 1.

Individually (Table S3), CXCL11 showed the strongest discrimination (AUC 0.785, bootstrap CI 0.675–0.873; sensitivity and specificity 0.71), followed by CXCL10 (0.773) and SLAMF1 (0.761). CXCL9 and IL-18R1 had complementary profiles, reaching 0.90 sensitivity (specificity 0.40) and 0.90 specificity (sensitivity 0.41), respectively. AUCs ranged from 0.641 to 0.785, indicating moderate discrimination for any single protein.

### Multi-marker predictive modelling

Among all pairwise (N=190) and triplet (N=1,140) combinations (Table S4), CXCL11 + TRAIL had the highest apparent AUC (0.833) and was the most frequently selected pair across bootstrap resamples (21%, vs ≤6% for any other pair). Its optimism-corrected AUC was 0.771, whereas the best triplet (CXCL11 + TRAIL + SCF; apparent AUC 0.849, selected in 3%) fell to 0.764, so a third protein added no discrimination. CXCL11, CXCL10 and TRAIL discriminated better in incident (n=18) than in prevalent TB (n=23) (AUC 0.84 vs 0.74, 0.81 vs 0.69 and 0.81 vs 0.67), although confidence intervals overlapped (Table S5). The CXCL11 + TRAIL score was not correlated with baseline CD4 count or CD4/CD8 ratio. Adding it to the clinical predictors increased the AUC from 0.59 to 0.85 overall and from 0.76 to 0.95 among incident cases (likelihood-ratio p<0.001), an incremental gain of 0.19–0.26 across apparent and bootstrap-corrected estimates (Table S6). In incident cases, CCL19, IL-18R1, IFN-γ and CSF-1 increased and DNER decreased as sampling approached TB diagnosis (p<0.05; Figure 2), mirroring the case–control comparison.

**Figure 2.**
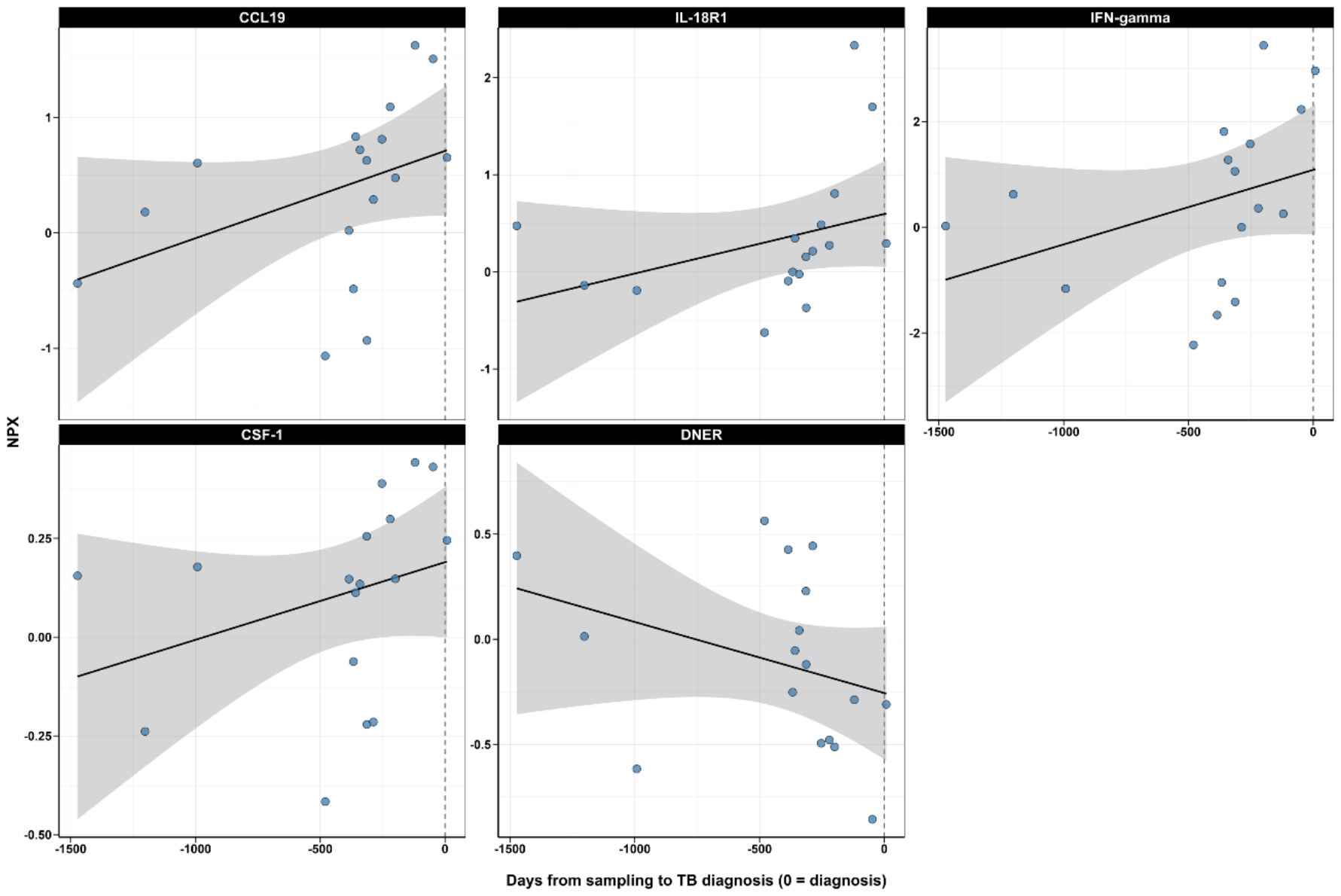
Plasma protein levels relative to time of TB diagnosis among incident cases. NPX of CCL19, IL-18R1, IFN-γ, CSF-1 and DNER plotted against days from sampling to TB diagnosis (0 = diagnosis). Lines show linear fits with 95% confidence bands.

## DISCUSSION

Using targeted plasma proteomics in a nationwide, low-incidence European cohort, we identified an inflammatory signature that differentiated PWH who developed TB from those who remained TB-free. This signature was dominated by interferon-γ–inducible chemokines and innate inflammatory mediators, with CXCL11 the most informative single marker and CXCL11 + TRAIL the most robust combination. Unlike prior proteomic work in PWH focused on incident, pre-diagnostic TB^8^, our analysis spanned both prevalent and incident disease and found the signature broadly shared across disease timing, suggesting a common inflammatory substrate rather than a correlate of established disease alone.

The largest changes involved IFN-γ and the IFN-γ–inducible chemokines CXCL9, CXCL10 and CXCL11, reflecting engagement of the IFN-γ–CXCR3 axis central to Th1 responses and macrophage recruitment during mycobacterial infection, where interferon-driven inflammation also tracks bacterial burden and disease extent ^9^. Several of these markers overlap with progression predictors in household contacts^10,11^ and CXCL10/IP-10 has been identified as an early marker of TB irrespective of HIV status^12^. This pro-inflammatory profile was accompanied by regulatory and exhaustion-associated proteins; IL-10 impairs antimycobacterial immunity experimentally^13^, while PD-1/PD-L1 signaling marks T-cell exhaustion in both active TB and chronic HIV^14^, and its elevation in cases relative to HIV-positive controls suggests checkpoint activation in TB beyond HIV alone^15^. Upregulation of TRAIL and reduction of SCF and DNER further indicated a perturbation implicating innate and adaptive arms.

After optimism correction, CXCL11 + TRAIL captured most of the discriminatory information; TRAIL contributed despite a modest individual effect, but a third protein added nothing. SLAMF1, the third strongest individual marker promotes macrophage–T cell antimycobacterial responses^16^ supporting its biological relevance. Because many of these mediators also rise in chronic HIV-associated inflammation and other infections^7^, indiscriminate application would generate excessive false positives; testing within a clinically defined higher-risk subgroup would raise pre-test probability. Consistent with this, CXCL11 + TRAIL added discrimination to the predictors of our clinical risk model^4^.

In prevalent cases, sampled at TB diagnosis before ART, the profile could reflect active disease compounded by uncontrolled viraemia; but a comparable signature in incident cases, also sampled before ART and before clinical TB, argues that these individuals already exhibited immune activation and dysregulation preceding disease. This is congruent with prognostic proteomic signatures that capture pre-clinical states in HIV-negative populations^6^, and with the Swiss HIV Cohort proteome, in which a pre-diagnostic inflammatory and B-cell signature predicted TB^8^. Qualitative immune defects that persist under ART, such as blunted alveolar-macrophage responses to *M. tuberculosis*, illustrate that vulnerability can outlast virological control^17^. Whether our signal reflects subclinical mycobacterial replication, HIV-driven inflammation, or both cannot be resolved here, and a contribution of baseline CD4 count and viraemia cannot be excluded, but its consistency across timing supports its value as a marker of vulnerability.

Our study has limitations. The sample was limited and the analysis exploratory, so the differentially expressed proteins are candidate signals rather than validated biomarkers, and subgroup comparisons were underpowered. Proximity-to-diagnosis analyses compared different individuals rather than within-person trajectories, and prevalent samples reflect established rather than incipient disease. TST and IGRA results could not be distinguished; and profiling was limited to a targeted inflammation panel. Findings derive from a specific low-incidence European population and require external validation before clinical use, through confirmation in independent cohorts, longitudinal case-cohort sampling to define the predictive window, and omic integration.

In PWH from a low-incidence European setting, plasma proteomic profiling identified an inflammatory signature dominated by IFN-γ–inducible chemokines and immune-regulatory mediators that distinguished individuals who developed TB from controls pointing to a common biological substrate across prevalent and incident disease. These exploratory signatures capture biological processes not reflected in routine clinical variables and, if integrated with clinical and sociodemographic data, could contribute to more precise targeted TB risk stratification in PWH in low-incidence settings.

## Data Availability

Data are not publicly available due to participant privacy and the data protection regulations of the Cohort of the Spanish HIV/AIDS Research Network (CoRIS). Data are available from the corresponding author upon reasonable request.

## ACKNOWLEDGMENTS

We thank all the patients and healthcare workers who participated in the study. This work was supported by Instituto de Salud Carlos III (PI21/00041, and PI24/00078 to SSV) and the European Union (NextGenerationEU); CIBERINFEC (IM23/INFEC/4 to SSV) and CIBER (IN24-01). The funder had no role in the study design, data collection, data analysis, data interpretation, or manuscript writing.

The HIV BioBank is supported by the Instituto de Salud Carlos III (PT20/00138) and the Spanish Networked Research Center on Bioengineering, Biomaterials and Nanomedicine (CIBER-BBN, CB22/01/00041). The CoRIS cohort is supported by CIBER (CB21/13/00091), the Instituto de Salud Carlos III, the Spanish Ministry of Science and Innovation, and the European Union–NextGenerationEU. CoRIS cohort members are listed in the Supplementary Appendix.

## AUTHOR’S CONTRIBUTIONS

R.N.: Conceptualization, Methodology, Formal Analysis, Investigation, Project Administration, Writing - original draft

S.G.H.: Conceptualization, Methodology, Formal Analysis, Investigation, Project Administration, Writing - original draft

S.M.: Investigation, Formal Analysis, Supervision, Writing - review & editing

S.S.V.: Conceptualization, Methodology, Validation, Formal Analysis, Investigation, Resources, Writing - review & editing, Supervision, Project administration, Funding acquisition

All authors have approved the final version of the manuscript.

## REFERENCES

1. World Health Organization. Global tuberculosis report 2025. Geneva: World Health Organization; 2025

2. Meintjes G, Maartens G. HIV-associated tuberculosis. N Engl J Med. 2024;391(4):343–355. doi:10.1056/NEJMra2308181

3. Virdee AK, Knudtzen FC, Llibre JM, et al. Risk of tuberculosis after achieving HIV virological suppression on antiretroviral therapy: a Danish nationwide prospective cohort study. Clin Infect Dis. 2025;80(4):854–863.

4. Navarro-Soler R, Muriel A, Fanciulli C, et al; CoRIS cohort. Towards tuberculosis elimination in people with HIV on antiretroviral therapy: evidence from a two-decade nationwide cohort in Spain. Infect Dis Poverty. 2026;15(1):30.

5. Santin M, Muñoz L, Rigau D. Interferon-γ release assays for the diagnosis of tuberculosis and tuberculosis infection in HIV-infected adults: a systematic review and meta-analysis. PLoS One. 2012;7(3):e32482.

6. Penn-Nicholson A, Hraha T, Thompson EG, et al. Discovery and validation of a prognostic proteomic signature for tuberculosis progression: a prospective cohort study. PLoS Med. 2019;16(4):e1002781.

7. Deeks SG, Tracy R, Douek DC. Systemic effects of inflammation on health during chronic HIV infection. Immunity. 2013;39(4):633–645.

8. Kusejko K, Arefian M, Duroux D, et al; Swiss HIV Cohort Study. Inflammation and B cell activation define a plasma proteome signature predicting tuberculosis in people with HIV. mBio. 2025;16(10):e01585–25.

9. Saraiva M, Branchett WJ, Rengarajan J, O’Garra A. The host immune response to Mycobacterium tuberculosis determining protection or disease progression. Nat Immunol. 2026;27(6):1104–1118.

10. Daniel EA, Thiruvengadam K, Rajamanickam A, et al. QuantiFERON supernatant-based host biomarkers predicting progression to active tuberculosis disease among household contacts of tuberculosis patients. Clin Infect Dis. 2023;76(10):1802–1813.

11. Rajamanickam A, Daniel EA, Gupte N, et al. Plasma biomarkers CRP, iFABP, and zonulin as predictors of tuberculosis progression in household contacts of pulmonary TB patients. Tuberculosis (Edinb). 2026;156:102720.

12. Wergeland I, Pullar N, Assmus J, et al. IP-10 differentiates between active and latent tuberculosis irrespective of HIV status and declines during therapy. J Infect. 2015;70(4):381–391.

13. Moreira-Teixeira L, Redford PS, Stavropoulos E, et al. T cell-derived IL-10 impairs host resistance to Mycobacterium tuberculosis infection. J Immunol. 2017;199(2):613–623.

14. Day CL, Kaufmann DE, Kiepiela P, et al. PD-1 expression on HIV-specific T cells is associated with T-cell exhaustion and disease progression. Nature. 2006;443(7109):350–354.

15. Sharma K, Sharma A, Arora SK. Mycobacterium tuberculosis modulates the expansion of terminally exhausted CD4+ and CD8+ T-cells in individuals with HIV-TB co-infection. Pathogens. 2025;14(8):802.

16. Krishna Prasad GVR, Grigsby SJ, Erkenswick GA, et al. Macrophage-T cell interactions promote SLAMF1 expression for enhanced TB defense. Nat Commun. 2025;16(1):6794.

17. Correa-Macedo W, Fava VM, Orlova M, et al. Alveolar macrophages from persons living with HIV show impaired epigenetic response to Mycobacterium tuberculosis. J Clin Invest. 2021;131(22):e148013.

18. Sobrino-Vegas P, Gutiérrez F, Berenguer J, et al. La cohorte de la red española de investigación en sida y su biobanco: organización, principales resultados y pérdidas al seguimiento. Enferm Infecc Microbiol Clin. 2011;29(9):645–653. doi:10.1016/j.eimc.2011.06.002

