## Supplementary Material for "Identifying tuberculosis in people with HIV in a low-incidence European setting: plasma CXCL11 and TRAIL as candidate biomarkers"

#### Supplementary Table 0. Covariates included in the propensity score model used to select matched controls.

| Covariate | Categories in the propensity score model |
| --- | --- |
| **HIV transmission mode** | Injection drug use; other routes |
| **Educational attainment** | No formal education/unknown; primary; secondary; university or higher |
| **Baseline HIV-RNA** | <100,000; ≥100,000 copies/mL |
| **Baseline CD4 count** | <200; 200–349; 350–499; ≥500 cells/µL |
| **Sex** | Male; female |
| **TB infection (LTBI) screening result** | Negative; positive; indeterminate; missing |
| **Age** | 18–30; 30–50; ≥50 years |
| **Smoking status** | Current; former; never; unknown |
| **Time from HIV diagnosis to ART initiation** | ≤30; 31–90; 91–180; >180 days |

*Propensity scores were estimated by logistic regression with TB status (case vs control) as the outcome, using covariates selected a priori for their association with TB risk in people with HIV and their potential to confound the relationship between proteomic profiles and TB status. Matching used a 1:1 nearest-neighbour algorithm with a caliper of 0.1 standard deviations of the logit of the propensity score, restricted to the region of common support and stratified by TB subgroup (prevalent, incident pre-ART, incident post-ART). Sample collection dates for controls were selected to correspond to those of their matched cases relative to ART initiation. Balance was assessed by standardized mean differences (<10% considered adequate), the pseudo-$R^2$ of the propensity model and the likelihood-ratio $\chi^2$ test in the matched sample. Baseline characteristics of cases and matched controls are shown in Supplementary Table 2. ART, antiretroviral therapy; LTBI, latent tuberculosis infection.*

### Supplementary Table 1. Sociodemographic, clinical, and immunovirological characteristics of TB cases and propensity score–matched controls, stratified by TB subgroup (N=79).

| | Control prevalent TB | Prevalent TB cases | Control pre-ART | Incident TB pre-ART | Control post-ART | Incident TB post-ART | Total | p |
|---|---|---|---|---|---|---|---|---|
| | **N=21** | **N=23** | **N=10** | **N=13** | **N=7** | **N=5** | **N=79** | |
| **Age, mean (SD)** | 51.2 (11.1) | 44.8 (8.2) | 50.8 (11.5) | 47.0 (16.6) | 54.3 (12.2) | 57.1 (10.4) | 49.2 (11.8) | 0.15 |
| **Sex** | | | | | | | | 0.52 |
| Male | 16 (76%) | 21 (91%) | 9 (90%) | 10 (77%) | 6 (86%) | 3 (60%) | 65 (82%) | |
| Female | 5 (24%) | 2 (9%) | 1 (10%) | 3 (23%) | 1 (14%) | 2 (40%) | 14 (18%) | |
| **Country of origin** | | | | | | | | 0.30 |
| Spain | 10 (48%) | 7 (30%) | 6 (60%) | 4 (31%) | 5 (71%) | 5 (100%) | 37 (47%) | |
| Western Europe | 3 (14%) | 1 (4%) | 1 (10%) | 2 (15%) | 1 (14%) | 0 (0%) | 8 (10%) | |
| Eastern Europe | 1 (5%) | 2 (9%) | 0 (0%) | 0 (0%) | 0 (0%) | 0 (0%) | 3 (4%) | |
| Sub-Saharan Africa | 2 (10%) | 2 (9%) | 0 (0%) | 0 (0%) | 0 (0%) | 0 (0%) | 4 (5%) | |
| Northern Africa | 0 (0%) | 0 (0%) | 1 (10%) | 0 (0%) | 0 (0%) | 0 (0%) | 1 (1%) | |
| Latin America | 5 (24%) | 11 (48%) | 2 (20%) | 7 (54%) | 1 (14%) | 0 (0%) | 26 (33%) | |
| **Educational attainment** | | | | | | | | 0.97 |
| No formal education | 1 (5%) | 1 (4%) | 0 (0%) | 1 (8%) | 0 (0%) | 0 (0%) | 3 (4%) | |
| Primary | 4 (19%) | 3 (13%) | 3 (30%) | 2 (15%) | 1 (14%) | 0 (0%) | 13 (16%) | |
| Lower secondary | 3 (14%) | 3 (13%) | 1 (10%) | 1 (8%) | 2 (29%) | 2 (40%) | 12 (15%) | |
| Secondary | 8 (38%) | 8 (35%) | 2 (20%) | 5 (38%) | 3 (43%) | 1 (20%) | 27 (34%) | |
| University or higher | 2 (10%) | 5 (22%) | 2 (20%) | 2 (15%) | 1 (14%) | 1 (20%) | 13 (16%) | |
| **HIV transmission route** | | | | | | | | 0.89 |
| MSM | 7 (33%) | 12 (52%) | 5 (50%) | 5 (38%) | 4 (57%) | 2 (40%) | 35 (44%) | |
| IDU | 3 (14%) | 1 (4%) | 0 (0%) | 0 (0%) | 0 (0%) | 1 (20%) | 5 (6%) | |
| Heterosexual | 10 (48%) | 8 (35%) | 4 (40%) | 7 (54%) | 3 (43%) | 2 (40%) | 34 (43%) | |
| Other | 0 (0%) | 1 (4%) | 0 (0%) | 1 (8%) | 0 (0%) | 0 (0%) | 2 (3%) | |
| Unknown | 1 (5%) | 1 (4%) | 1 (10%) | 0 (0%) | 0 (0%) | 0 (0%) | 3 (4%) | |
| **Baseline CD4 count, cells/µL** | | | | | | | | 0.81 |
| <200 | 13 (61.9%) | 13 (56.5%) | 7 (70.0%) | 10 (76.9%) | 4 (57.1%) | 2 (40.0%) | 49 (62.0%) | |
| 200–349 | 1 (4.8%) | 3 (13.0%) | 0 (0.0%) | 1 (7.7%) | 1 (14.3%) | 0 (0.0%) | 6 (7.6%) | |
| 350–499 | 4 (19.0%) | 3 (13.0%) | 0 (0.0%) | 0 (0.0%) | 1 (14.3%) | 1 (20.0%) | 9 (11.4%) | |
| ≥500 | 3 (14.3%) | 4 (17.4%) | 3 (30.0%) | 2 (15.4%) | 1 (14.3%) | 2 (40.0%) | 15 (19.0%) | |
| **Baseline HIV-RNA, copies/mL** | | | | | | | | 0.66 |
| <100,000 | 9 (42.9%) | 7 (30.4%) | 5 (50.0%) | 6 (46.2%) | 5 (71.4%) | 3 (60.0%) | 35 (44.3%) | |
| ≥100,000 | 11 (52.4%) | 16 (69.6%) | 5 (50.0%) | 6 (46.2%) | 2 (28.6%) | 2 (40.0%) | 42 (53.2%) | |
| Missing | 1 (4.8%) | 0 (0.0%) | 0 (0.0%) | 1 (7.7%) | 0 (0.0%) | 0 (0.0%) | 2 (2.5%) | |

| | | | | | | | | |
|---|---|---|---|---|---|---|---|---|
| **CD4/CD8 ratio, mean (SD)** | 0.35 (0.42) | 0.31 (0.42) | 0.49 (0.79) | 0.21 (0.28) | 0.27 (0.47) | 0.67 (0.58) | 0.35 (0.48) | 0.49 |
| **Smoking status** | | | | | | | | 0.89 |
| Current smoker | 6 (29%) | 7 (30%) | 1 (10%) | 2 (15%) | 3 (43%) | 2 (40%) | 21 (27%) | |
| Former smoker | 1 (5%) | 3 (13%) | 1 (10%) | 1 (8%) | 1 (14%) | 0 (0%) | 7 (9%) | |
| Non-smoker | 9 (43%) | 6 (26%) | 4 (40%) | 7 (54%) | 1 (14%) | 1 (20%) | 28 (35%) | |
| Unknown | 5 (24%) | 7 (30%) | 4 (40%) | 3 (23%) | 2 (29%) | 2 (40%) | 23 (29%) | |

*Data are presented as n (%) or mean (SD). p-values were calculated using chi-square or Fisher’s exact test for categorical variables and ANOVA for continuous variables. MSM, men who have sex with men; IDU, injection drug use; ART, antiretroviral therapy.*

**Supplementary Table 2. Differential expression of all 76 analysed proteins.** Proteins ranked by decreasing $\log_2$ fold change; the 20 proteins with FDR<0.05 are shown in bold.

| Protein | $\log_2$ fold change (TB vs control) | p-value | FDR-adjusted p-value | FDR<0.05 |
| --- | --- | --- | --- | --- |
| **IFN-γ** | 1.83 | 0.002 | 0.012 | Yes |
| **CXCL11** | 1.51 | $7.0×10^{-6}$ | $5.4×10^{-4}$ | Yes |
| **CXCL10** | 1.08 | $1.8×10^{-5}$ | $6.9×10^{-4}$ | Yes |
| **CXCL9** | 1.06 | $3.2×10^{-4}$ | 0.005 | Yes |
| **CDCP1** | 1.04 | $6.3×10^{-5}$ | 0.001 | Yes |
| **IL-10** | 0.98 | 0.013 | 0.049 | Yes |
| CXCL5 | 0.93 | 0.022 | 0.070 | No |
| **MCP-3** | 0.90 | $9.8×10^{-4}$ | 0.010 | Yes |
| IL6 | 0.88 | 0.042 | 0.100 | No |
| **CCL19** | 0.87 | 0.002 | 0.012 | Yes |
| **CXCL1** | 0.81 | 0.012 | 0.049 | Yes |
| **TNF** | 0.79 | 0.001 | 0.011 | Yes |
| IL-12B | 0.71 | 0.020 | 0.070 | No |
| **CCL3** | 0.70 | 0.001 | 0.011 | Yes |
| **MCP-2** | 0.70 | 0.001 | 0.010 | Yes |
| **SLAMF1** | 0.69 | $4.5×10^{-5}$ | 0.001 | Yes |
| **PD-L1** | 0.64 | $9.4×10^{-4}$ | 0.010 | Yes |
| CCL20 | 0.63 | 0.054 | 0.115 | No |
| **IL-18R1** | 0.61 | 0.002 | 0.012 | Yes |
| EN-RAGE | 0.55 | 0.278 | 0.399 | No |
| CXCL6 | 0.52 | 0.023 | 0.070 | No |
| CX3CL1 | 0.51 | 0.015 | 0.053 | No |
| **Flt3L** | 0.48 | 0.009 | 0.041 | Yes |
| MMP-1 | 0.48 | 0.039 | 0.100 | No |
| IL-22 RA1 | 0.47 | 0.055 | 0.115 | No |
| SIRT2 | 0.41 | 0.253 | 0.377 | No |
| MCP-1 | 0.38 | 0.052 | 0.115 | No |
| CD40 | 0.38 | 0.038 | 0.100 | No |
| TNFRSF9 | 0.38 | 0.098 | 0.174 | No |
| TNFB | 0.37 | 0.056 | 0.115 | No |
| AXIN1 | 0.37 | 0.306 | 0.422 | No |
| IL8 | 0.37 | 0.208 | 0.327 | No |
| IL7 | 0.35 | 0.042 | 0.100 | No |
| CCL23 | 0.34 | 0.072 | 0.138 | No |
| VEGFA | 0.32 | 0.022 | 0.070 | No |
| CCL4 | 0.32 | 0.089 | 0.160 | No |
| ADA | 0.31 | 0.211 | 0.327 | No |
| uPA | 0.30 | 0.024 | 0.070 | No |
| TNFSF14 | 0.29 | 0.182 | 0.300 | No |
| **TRAIL** | 0.29 | 0.006 | 0.027 | Yes |
| CD6 | 0.27 | 0.457 | 0.589 | No |
| CD8A | 0.26 | 0.061 | 0.121 | No |
| **CSF-1** | 0.24 | 0.012 | 0.049 | Yes |
| STAMBP | 0.24 | 0.363 | 0.484 | No |
| OPG | 0.23 | 0.048 | 0.111 | No |
| FGF-21 | 0.22 | 0.661 | 0.761 | No |
| LAP TGF-beta-1 | 0.22 | 0.025 | 0.070 | No |
| CCL28 | 0.22 | 0.154 | 0.261 | No |
| LIF-R | 0.21 | 0.073 | 0.138 | No |
| CD244 | 0.21 | 0.189 | 0.305 | No |
| GDNF | 0.20 | 0.146 | 0.252 | No |
| MCP-4 | 0.14 | 0.277 | 0.399 | No |
| IL18 | 0.14 | 0.633 | 0.752 | No |
| CST5 | 0.13 | 0.296 | 0.416 | No |

| Protein | $\log_2$ fold change (TB vs control) | p-value | FDR-adjusted p-value | FDR<0.05 |
| --- | --- | --- | --- | --- |
| IL-15RA | 0.13 | 0.311 | 0.422 | No |
| ST1A1 | 0.12 | 0.507 | 0.631 | No |
| 4E-BP1 | 0.06 | 0.625 | 0.752 | No |
| IL-10RB | 0.05 | 0.541 | 0.663 | No |
| MMP-10 | 0.05 | 0.424 | 0.556 | No |
| HGF | 0.03 | 0.831 | 0.853 | No |
| CCL25 | 0.03 | 0.798 | 0.831 | No |
| IL-10RA | 0.01 | 0.956 | 0.956 | No |
| CD5 | 0.00 | 0.764 | 0.807 | No |
| CCL11 | -0.01 | 0.742 | 0.794 | No |
| FGF-19 | -0.02 | 0.898 | 0.910 | No |
| IL-17C | -0.08 | 0.713 | 0.785 | No |
| NT-3 | -0.08 | 0.658 | 0.761 | No |
| FGF-23 | -0.09 | 0.681 | 0.772 | No |
| TWEAK | -0.15 | 0.041 | 0.100 | No |
| TRANCE | -0.16 | 0.479 | 0.607 | No |
| CASP-8 | -0.22 | 0.695 | 0.777 | No |
| OSM | -0.25 | 0.727 | 0.789 | No |
| **DNER** | -0.25 | 0.005 | 0.025 | Yes |
| IL-17A | -0.28 | 0.075 | 0.139 | No |
| TGF-alpha | -0.28 | 0.221 | 0.336 | No |
| **SCF** | -0.67 | 0.002 | 0.013 | Yes |

*Of the 92 proteins in the panel, 16 with more than 35% of samples below the limit of detection were excluded. FDR, false discovery rate.*

**Supplementary Table 3. Individual discriminatory performance of the 20 TB-associated proteins.** Proteins ranked by decreasing AUC.

| Protein | AUC (95% CI) | Sensitivity (95% CI) | Specificity (95% CI) | PPV | NPV |
|---|---|---|---|---|---|
| **CXCL11** | 0.785 (0.675–0.873) | 0.71 (0.40–0.96) | 0.71 (0.44–0.98) | 0.71 | 0.71 |
| **CXCL10** | 0.773 (0.663–0.858) | 0.71 (0.42–0.96) | 0.71 (0.42–0.95) | 0.71 | 0.71 |
| **SLAMF1** | 0.761 (0.651–0.860) | 0.71 (0.43–0.98) | 0.71 (0.40–0.93) | 0.71 | 0.71 |
| **TNF** | 0.737 (0.602–0.841) | 0.71 (0.58–0.97) | 0.71 (0.39–0.84) | 0.71 | 0.71 |
| **IL-10** | 0.737 (0.617–0.846) | 0.73 (0.61–0.96) | 0.74 (0.41–0.84) | 0.73 | 0.74 |
| **TRAIL** | 0.737 (0.616–0.831) | 0.68 (0.40–0.95) | 0.69 (0.40–0.93) | 0.68 | 0.69 |
| **CDCP1** | 0.737 (0.623–0.835) | 0.73 (0.59–0.92) | 0.74 (0.44–0.86) | 0.73 | 0.74 |
| **IFN-γ** | 0.725 (0.594–0.824) | 0.66 (0.36–0.95) | 0.67 (0.36–0.95) | 0.66 | 0.67 |
| **CXCL9** | 0.713 (0.595–0.809) | 0.90 (0.37–0.97) | 0.40 (0.36–0.95) | 0.60 | 0.81 |
| **CSF-1** | 0.713 (0.596–0.816) | 0.68 (0.38–0.95) | 0.69 (0.38–0.93) | 0.68 | 0.69 |
| **SCF** | 0.707 (0.588–0.807) | 0.71 (0.38–0.86) | 0.69 (0.42–0.93) | 0.69 | 0.71 |
| **CCL19** | 0.701 (0.592–0.811) | 0.68 (0.41–0.96) | 0.69 (0.36–0.88) | 0.68 | 0.69 |
| **PD-L1** | 0.689 (0.578–0.817) | 0.63 (0.35–1.00) | 0.64 (0.35–0.93) | 0.63 | 0.64 |
| **CCL3** | 0.688 (0.574–0.814) | 0.68 (0.37–0.88) | 0.69 (0.41–0.94) | 0.68 | 0.69 |
| **IL-18R1** | 0.688 (0.571–0.809) | 0.41 (0.33–0.90) | 0.90 (0.40–0.97) | 0.81 | 0.61 |
| **MCP-2** | 0.677 (0.571–0.800) | 0.63 (0.34–0.94) | 0.64 (0.35–0.95) | 0.63 | 0.64 |
| **MCP-3** | 0.677 (0.574–0.801) | 0.66 (0.35–0.89) | 0.67 (0.38–0.95) | 0.66 | 0.67 |
| **DNER** | 0.671 (0.564–0.795) | 0.68 (0.38–0.83) | 0.67 (0.55–0.91) | 0.67 | 0.68 |
| **Flt3L** | 0.665 (0.550–0.777) | 0.61 (0.32–0.92) | 0.62 (0.35–0.95) | 0.61 | 0.62 |
| **CXCL1** | 0.641 (0.525–0.765) | 0.63 (0.32–0.88) | 0.64 (0.36–0.91) | 0.63 | 0.64 |

*Logistic regression with TB status as outcome and NPX quartile (from the combined case–control distribution) as predictor. Sensitivity, specificity, PPV and NPV at the threshold maximising the Youden index. 95% percentile CIs for AUC, sensitivity and specificity from 1,000 participant-level bootstrap resamples, re-deriving quartile boundaries and threshold in each resample. AUC, area under the receiver operating characteristic curve; CI, confidence interval; PPV, positive predictive value; NPV, negative predictive value.*

**Supplementary Table 4. Top-ranked protein pairs and triplets for TB discrimination.** The 15 combinations with the highest apparent AUC among all pairs (A) and triplets (B) of the 20 TB-associated proteins.

| Rank | Combination | Apparent AUC | Selected as best in bootstrap, n (%) |
| --- | --- | --- | --- |
| **A. Protein pairs (N=190)** | | | |
| 1 | CXCL11 + TRAIL | 0.833 | 214 (21.4%) |
| 2 | CXCL11 + SLAMF1 | 0.819 | 54 (5.4%) |
| 3 | CXCL10 + SCF | 0.813 | 20 (2.0%) |
| 4 | CXCL11 + IL-10 | 0.812 | 43 (4.3%) |
| 5 | CXCL10 + SLAMF1 | 0.810 | 12 (1.2%) |
| 6 | CXCL10 + TRAIL | 0.809 | 17 (1.7%) |
| 7 | CXCL11 + SCF | 0.805 | 41 (4.1%) |
| 8 | SLAMF1 + TRAIL | 0.804 | 58 (5.8%) |
| 9 | CXCL11 + CXCL10 | 0.802 | 1 (0.1%) |
| 10 | IL-10 + SLAMF1 | 0.801 | 46 (4.6%) |
| 11 | CXCL11 + CDCP1 | 0.801 | 14 (1.4%) |
| 12 | CXCL11 + DNER | 0.798 | 24 (2.4%) |
| 13 | TRAIL + SCF | 0.797 | 44 (4.4%) |
| 14 | CDCP1 + TRAIL | 0.796 | 37 (3.7%) |
| 15 | CXCL11 + CCL3 | 0.795 | 13 (1.3%) |
| **B. Protein triplets (N=1,140)** | | | |
| 1 | CXCL11 + TRAIL + SCF | 0.849 | 34 (3.4%) |
| 2 | CXCL11 + CDCP1 + TRAIL | 0.840 | 14 (1.4%) |
| 3 | CXCL11 + SLAMF1 + TRAIL | 0.838 | 23 (2.3%) |
| 4 | CXCL11 + TRAIL + DNER | 0.837 | 9 (0.9%) |
| 5 | CXCL11 + TNF + TRAIL | 0.836 | 7 (0.7%) |
| 6 | CXCL11 + CCL19 + TRAIL | 0.836 | 19 (1.9%) |
| 7 | CXCL11 + CXCL10 + TRAIL | 0.835 | 3 (0.3%) |
| 8 | CXCL11 + CXCL9 + TRAIL | 0.835 | 6 (0.6%) |
| 9 | CXCL11 + PD-L1 + TRAIL | 0.835 | 13 (1.3%) |
| 10 | CXCL11 + TRAIL + CSF-1 | 0.835 | 16 (1.6%) |
| 11 | CXCL10 + TRAIL + SCF | 0.834 | 8 (0.8%) |
| 12 | CXCL11 + Flt3L + TRAIL | 0.834 | 5 (0.5%) |
| 13 | CXCL11 + MCP-2 + TRAIL | 0.834 | 31 (3.1%) |
| 14 | CXCL11 + MCP-3 + TRAIL | 0.834 | 5 (0.5%) |
| 15 | CXCL11 + CXCL1 + TRAIL | 0.834 | 15 (1.5%) |

*Logistic regression with NPX quartiles of each protein as predictors. Apparent AUCs were estimated in the full dataset. Optimism was estimated by nested bootstrap (1,000 participant-level resamples), repeating the full exhaustive search in each resample and evaluating the selected combination in the original data; the last column shows how often each combination was selected as best across resamples. Optimism-corrected AUC of the best pair (CXCL11 + TRAIL): 0.771 (mean optimism 0.062); of the best triplet (CXCL11 + TRAIL + SCF): 0.764 (mean optimism 0.085). Across pair resamples, TRAIL and CXCL11 were the most frequently selected proteins (47.7% and 46.5%).*

### Supplementary Table 5. Discrimination of selected proteins by TB timing (incident vs prevalent).

| Protein | TB timing | Samples (TB/control) | AUC (95% CI) | Sensitivity | Specificity | PPV | NPV |
|---|---|---|---|---|---|---|---|
| **CXCL11** | Incident | 39 (18/21) | 0.837 (0.669–0.945) | 0.56 | 1.00 | 1.00 | 0.72 |
| | Prevalent | 44 (23/21) | 0.739 (0.600–0.883) | 0.91 | 0.43 | 0.64 | 0.82 |
| **CXCL10** | Incident | 39 (18/21) | 0.811 (0.650–0.939) | 0.78 | 0.76 | 0.74 | 0.80 |
| | Prevalent | 44 (23/21) | 0.694 (0.530–0.853) | 0.65 | 0.67 | 0.68 | 0.64 |
| **TRAIL** | Incident | 39 (18/21) | 0.811 (0.658–0.934) | 0.83 | 0.81 | 0.79 | 0.85 |
| | Prevalent | 44 (23/21) | 0.671 (0.510–0.819) | 0.65 | 0.67 | 0.68 | 0.64 |
| **CXCL9** | Incident | 39 (18/21) | 0.710 (0.518–0.870) | 0.67 | 0.67 | 0.63 | 0.70 |
| | Prevalent | 44 (23/21) | 0.694 (0.509–0.844) | 0.91 | 0.43 | 0.64 | 0.82 |

*Logistic regression with NPX quartile as predictor, fitted separately within each TB timing stratum (each stratum includes its own matched controls); threshold set by the Youden index. 95% percentile CIs for AUC from 1,000 participant-level bootstrap resamples within each stratum. AUC, area under the receiver operating characteristic curve; PPV, positive predictive value; NPV, negative predictive value.*

### Supplementary Table 6. Incremental discrimination of CXCL11 + TRAIL over clinical predictors of TB.

| Model | N | Apparent AUC | Optimism-corrected AUC | ΔAUC vs clinical (apparent / corrected) | Likelihood-ratio test |
| --- | --- | --- | --- | --- | --- |
| **All samples** | | | | | |
| CXCL11 + TRAIL | 83 | 0.833 | 0.771 | — | — |
| Clinical predictors* | 81 | 0.591 | NA | — | — |
| Clinical predictors* + CXCL11 + TRAIL | 81 | 0.853 | NA | 0.262 / NA | $\chi^2=31.3$; $p=2.3\times10^{-8}$ |
| **Incident TB subset** | | | | | |
| Clinical predictors† | 38 | 0.762 | 0.584‡ | — | — |
| Clinical predictors† + CXCL11 + TRAIL | 38 | 0.952 | 0.819‡ | 0.190 / 0.235‡ | $\chi^2=16.3$; $p=5.4\times10^{-5}$ |

*CXCL11 + TRAIL: logistic regression on NPX quartiles of both proteins; optimism-corrected AUC from the nested bootstrap of the pairwise search (Supplementary Table 4). *Injection drug use, educational attainment (university vs other) and baseline HIV-RNA, from our published clinical model; standard logistic regression; two samples excluded for missing data. †As above plus TB infection screening result; Firth-penalized logistic regression. ‡Bootstrap optimism correction (1,000 participant-level resamples, transmission route collapsed to two categories; 740 valid resamples). These estimates are approximate because sparse predictor categories prevented valid resampling in 26% of replicates; apparent AUCs for this specification were 0.703 (clinical) and 0.894 (combined). Controls were propensity-score matched on several of these clinical predictors, which attenuates their discrimination in this sample. ΔAUC, difference in AUC; NA, not assessed.*

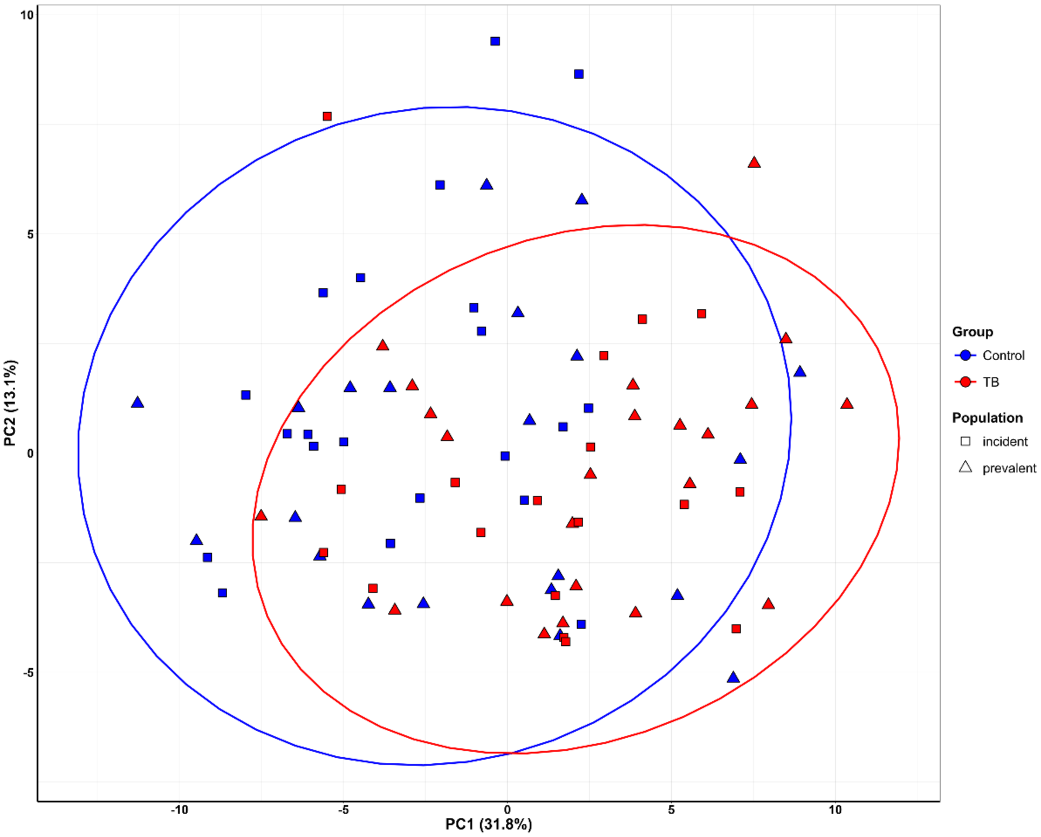


**Supplementary Figure 1. Principal component analysis of plasma proteomic profiles in TB cases (red) and controls (blue).** Shape indicates TB timing (squares: incident; triangles: prevalent). Ellipses represent 95% confidence regions for each group. The first two components accounted for 31.8% and 13.1% of total variance. NPX, Normalized Protein eXpression.

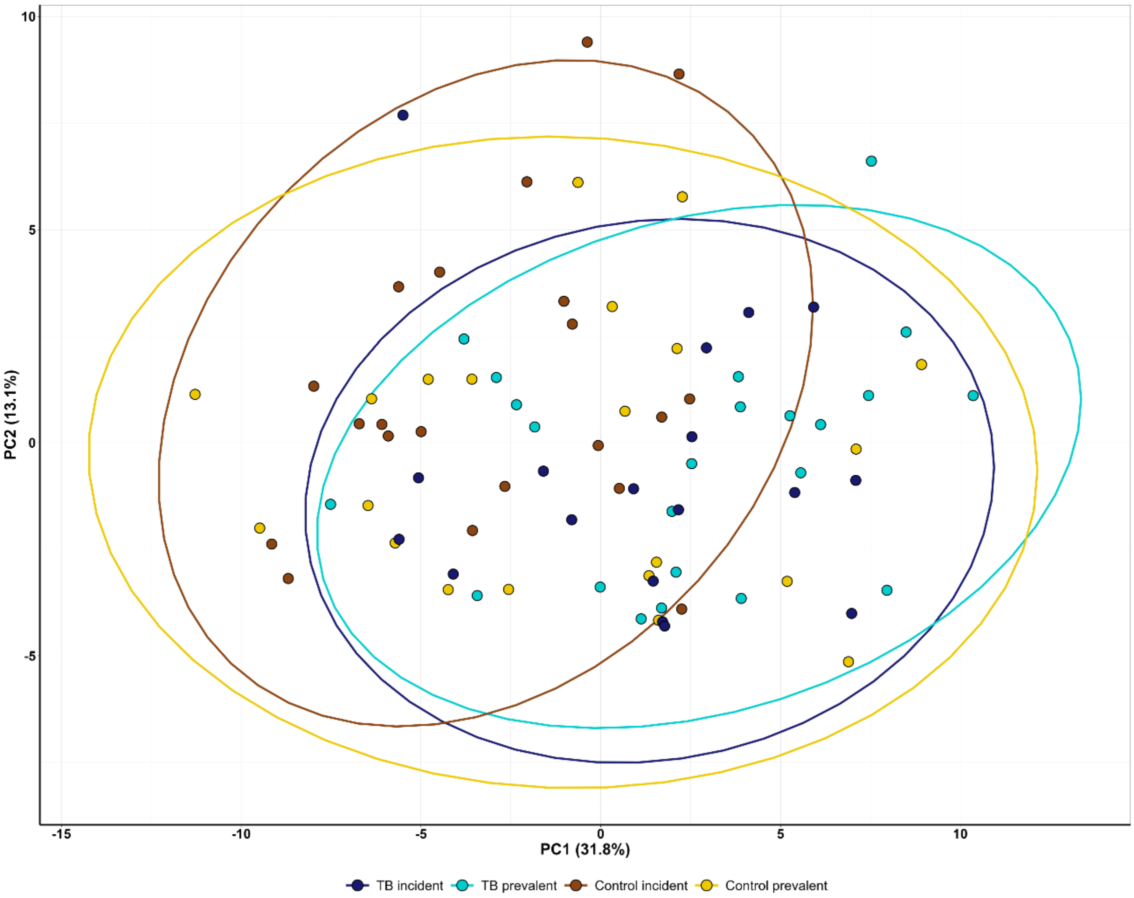


**Supplementary Figure 2. Principal component analysis with 95% confidence ellipses drawn separately for each subgroup** TB incident (dark blue), TB prevalent (cyan), control incident (dark brown), and control prevalent (gold). Extensive overlap among the four ellipses indicates no distinct proteomic clustering by TB timing.

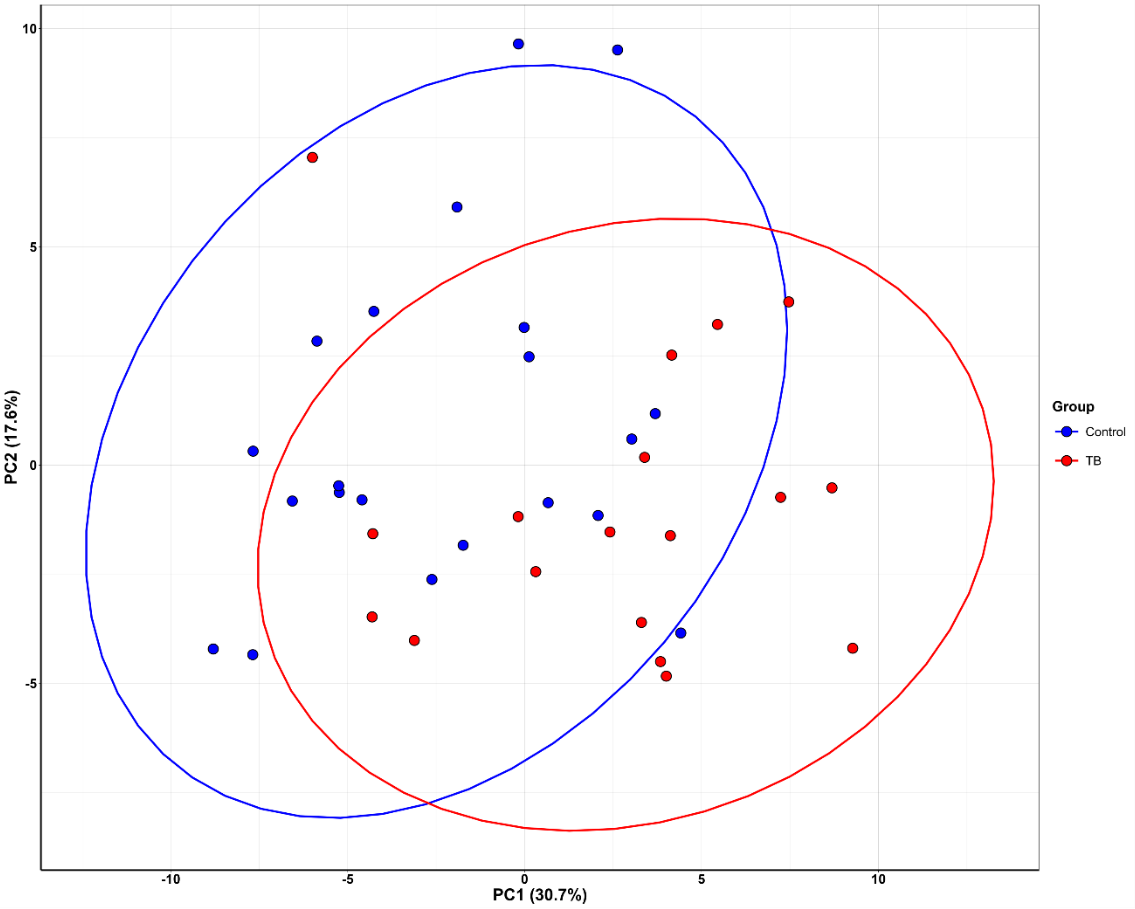



**Supplementary Figure 3. Principal component analysis restricted to incident TB cases and their matched controls (n=39)**. The first two components accounted for 30.7% and 17.6% of total variance. Partial separation between TB (red) and control (blue) groups was observed, without complete discrimination.

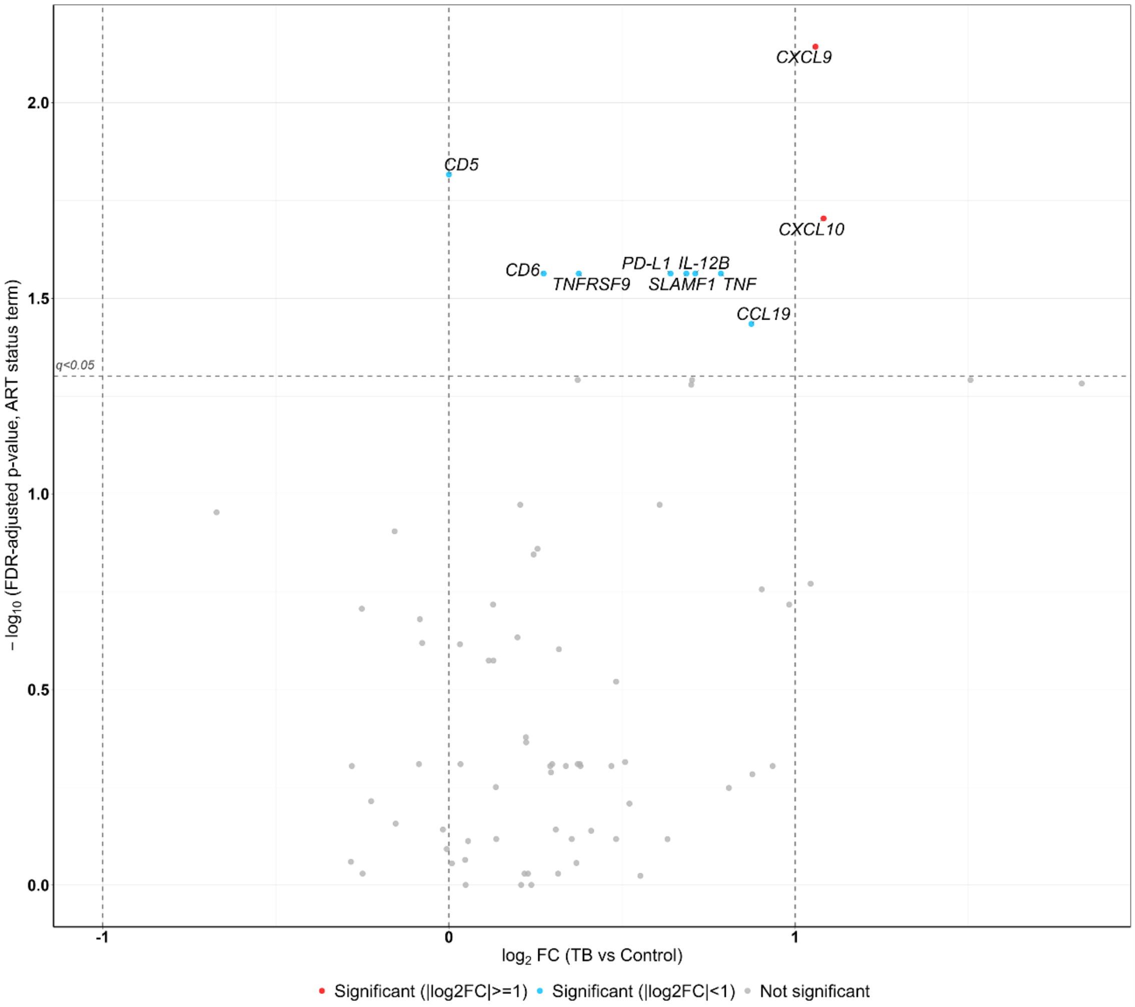



**Supplementary Figure 4. Association of protein levels with ART exposure at sampling.** Volcano plot of the 76 analysed proteins showing the $\log_2$ fold change (TB vs control) on the x-axis and the $-\log_{10}$ FDR-adjusted p-value for the ART status term (pre-ART vs post-ART) on the y-axis, from the same linear mixed model used for differential expression (adjusted for TB timing, sex, region of origin and HCV coinfection, with a random intercept per participant). The horizontal dashed line marks FDR = 0.05; vertical dashed lines mark $\log_2$FC of −1, 0 and +1. Proteins significantly associated with ART status are shown in red ($|\log_2 \text{FC}| \geq 1$ for TB vs control) or blue ($|\log_2 \text{FC}| < 1$); non-significant proteins are shown in grey. Ten proteins were associated with ART status, six of which were also associated with TB (CXCL9, CXCL10, PD-L1, SLAMF1, TNF and CCL19).

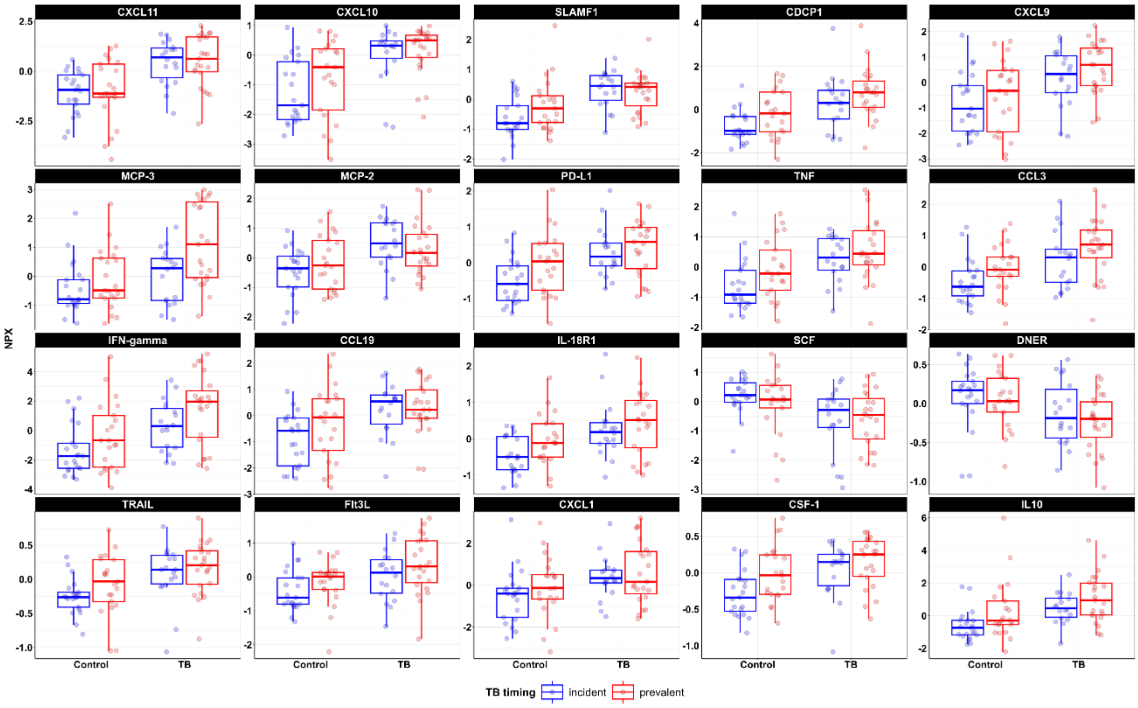


**Supplementary Figure 5. Distribution of NPX values for the 20 differentially expressed proteins in TB cases and controls, stratified by TB timing (blue: incident; red: prevalent).** Proteins are arranged by decreasing statistical significance from the adjusted model. Boxes represent the interquartile range with the median indicated by horizontal lines; individual data points are overlaid.

### Supplementary Appendix. Participating centres and investigators of the Cohort of the Spanish HIV/AIDS Research Network (CoRIS)

CoRIS Executive committee:
Santiago Moreno, Inma Jarrín, David Dalmau, M Luisa Navarro, Federico Garcia, Eva Poveda, Jose Antonio Iribarren, Félix Gutiérrez, Francesc Vidal, Juan Berenguer, Juan González.

Centres and investigators involved in CoRIS cohort are listed below: CoRIS Coordination Unit Inma Jarrín, Cristina Moreno, Marta Rava, Rebeca Izquierdo, Cristina Marco-Sánchez, Soraya Bernabé. BioBanK HIV Hospital General Universitario Gregorio Marañón Miguel Ángel Idoate Gastearena, Silvia Criado Santiago, David González López, Coral Gómez Rico, Jorge Gallego de la Fuente, José Luis Jiménez. Centro Nacional de Biotecnología. Consejo Superior de Investigaciones Científicas (CSIC) (Madrid) Carmen Elena Gomez Rodriguez, Juan Francisco Garcia Arriaza, Laura Sin Diaz, Beatriz Perdiguero de la Torre, Laura Marcos Villar, Patricia Perez Ramirez, Enrique Alvarez Coruña, David Astorgano Lopez, Cristina Sanchez Corzo. Centro Nacional de Microbiología (Majadahonda) Maria Teresa Coiras Lopez, Victor Sanchez Merino, Salvador Resino García. Centro Sanitario Sandoval (Madrid) Jorge Del Romero-Guerrero, Montserrat Raposo, Teresa Puerta-López, Mar Vera, Begoña Baza, Laura Dans Villán, Ruben Linares Navarro, Ines Armenteros Yeguas, Eva Orviz-García, Santiago Fernández Castelao, Jorge Pérez García, Mauricio Escobar Porcel, Adriana Pinto Martínez, Mirimam Goicoechea García, Ander González Sarría. Complejo Hospitalario Universitario a Coruña (CHUAC) (A Coruña) Pilar Vázquez, Brais Castelo, Álvaro Mena, Soledad López, Verónica Pazos López. Hospital Álvaro Cunqueiro (Vigo) Eva Poveda, Alexandre Pérez, Luis Morano, Raquel Lama, Antonio Ocampo, Jacobo Alonso, Inés Martínez, Aida López-López. Hospital Clínic de Barcelona (Barcelona) José Luis Blanco Arévalo, Sergi Anguera, Pilar Callau Cabrera, Josep Mallolas Masferrer, José Alcamí Pertejo, Sonsoles Sánchez-Palomino, Núria Climent, Ana González-Cordón, Montse Laguno Centeno, María Martínez-Rebollar, Juan Ambrosioni, Berta Torres, Lorena de la Mora, Alexy Inciarte, Esteban Martínez, José Maria Miró, Abiu Sempere, Julia Calvo, Iván Chivite, David García, Alberto Foncillas, Daniela Malano, Montse Plana, Roger Llobet, Estela Solbes, Octavi Román, Rona Sagarra, Vanesa Guilera, Gemma Olmeda, Paula Arreba, María José Rodríguez, Emma Fernández, Ana Rodríguez, Alba Ortega, Raquel Aguiló, Laura Novell, Cristina Rovira, Carmen Hurtado, Maria José Maleno, Andrea Rodriguez, Victor Casanova, Sonia Vicens, Alejandro Sánchez-Molina, Elisa Moraga, Eva Ariza Vioque. Hospital Clínico San Carlos (Madrid) Vicente Estrada, Nieves Sanz, Noemí Cabello-Clotet, María José Núñez, Ana Muñoz, Juncal Pérez-Somarriba, Reynaldo Homen, Rafael Rubio-Martín, Susana Olmedo, Julia Barrado, Philip Wikman. Hospital Clínico Universitario de Valencia (Valencia) María José Galindo, Ángela Pradilla, Ana Ferrer, Anaïs Corma Gómez, Maria Rosa Oltra Sempere, Andreu Belmonte Domingo. Hospital Costa del Sol (Marbella) Julián Olalla, Francis Ruiz, Javier Pérez, Alfonso del Arco, Javier de la Torre, Francisca Ruiz. Hospital de Dénia (Dénia) Carlos de Andrés David, Carla Pérez Server, Karenina Antelo Cuéllar, Inmaculada Poquet Catalá, María Josefa de la Asunción Villaverde, Laira Navarro Peiró, Carla Pérez Server. Hospital del Mar (Barcelona) Roberto Güerri Fernández, Juan Du, Cecilia Canepa, Natalia García Giralt, Jade Soldado, Irene Carbonell, María José Fernández Quiroga, Miquel

Ariño. Hospital General Universitario De Elche (Elche) Félix Gutiérrez, Mar Masiá, Leandro López, Jennifer Vallejo, Melissa Bello Pérez, Sergio Padilla, Rafael Pascual, Marta Fernández, Antonio Galiana, José Alberto García, Josep Xavier Barber, Javier Garcia Abellan, Guillermo Telenti, Angela Botella, Paula Mascarell, Lidia García-Sánchez, Nuria Ena, Jennifer Vallejo, Nieves Gonzalo-Jimenez, Montserrat Ruiz, Christian Ledesma Mejías, Santiago López Gil, María Espinosa Pérez, María del Mar Alcalde Encinas, José García García, Rosario Hernández Ros, José Carlos Escribano Stable, Marouane Menchi Elanci, María del Mar García Navarro, Miguel Bardellini Ortiz. Hospital General Universitario Dr Balmis (Alicante) Sergio Reus, Irene Portilla, Esperanza Merino, Juan Carlos Rodríguez, Livia Giner, Vicente Boix, Diego Torrus, Héctor Pinargote, Pilar González de la Aleja García-Luengo, Jimena Terán Pérez, Claudia Paula Boix Rodríguez. Hospital General Universitario Gregorio Marañón (Madrid) Cristina Diez, Isabel Gutiérrez, Juan Berenguer, Margarita Ramírez, Teresa AldamizEchevarría, Francisco Tejerina, Leire Pérez-Latorre, Chiara Fanciulli, Saray Corral. Hospital General Universitario Reina Sofía (Murcia) Enrique Bernal, María Dolores Hernández, Antonia Alcaraz, Joaquín Bravo, Ángeles Muñoz Pérez, Cristina Tomás Jimenez, Salvador Valero Cifuentes, Eva García-Villalba, Rebeca Mondaray Marín, Elena Guijarro-Westermeyer, Rodrigo Martínez-Rodríguez, José Miguel Gómez Verdú. Hospital General Universitario Santa Lucía (Cartagena) Onofre Juan Martínez, Lorena Martinez, Francisco Jesús Vera, Josefina García, Begoña Alcaraz, Sergio Guillén Martínez, Patricia Carles García, Tomás Bruno Pérez, Valerio Campos Rodríguez, Mª Reyes García Otón. Hospital Reina Sofía (Córdoba) Antonio Rivero-Román, Laura Ruiz-Torres, Antonio Rivero-Juárez, Pedro López-López, Manuel Mario Frias Casas, Ángela Camacho, Ignacio Pérez, Diana Corona, Javier Manuel Caballero, Marina Gallo Marín, María Casares, Lucía Ríos-Muñoz, Claudia Ferreira-Tata. Hospital Universitari de Tarragona Joan XXIII (Tarragona) Joaquim Peraire, Anna Rull, Anna Martí, Consuelo Viladés, Beatriz Villar, Lluïsa Guillem, Marina Flores. Hospital Universitari Germans Trías i Pujol de Badalona Javier Martínez Picado Hospital Universitari Mutua Terrassa (Terrassa) David Dalmau, Dolors Martínez Doménech, Cristina Figueras, Mireia Cairó, Javier MartinezLacasa, Roser Font, Laura Gisbert. Hospital Universitario 12 de Octubre (Madrid) Rafael Rubio, Otilia Bisbal, David Rial-Crestelo, María de Lagarde, Laura Bermejo, Mireia Santacreu, Juan Martín Torres, Belén Sánchez-López. Hospital Universitario Central de Asturias (Oviedo) Víctor Asensi, Javier Díaz-Arias, Rebeca Cabo-Magadan, Lorena Fernández, Maria RivasCarmenado, Rita Garcia Jimenez. Hospital Universitario Clínico San Cecilio (Granada) Federico García, Clara Martínez, Maite Laperal, Leopoldo Muñoz Medina, Marta ÁlvarezEstevez, Natalia Chueca-Porcuna, David Vinuesa-García, Adolfo de Salazar-González, Ana Fuentes-López, Emilio Guirao, Andrés Ruiz-Sancho, Francisco Anguita, Naya Faro, Lucia Chaves, Marta Illescas, Paloma Muñoz-Baez, Lucía Pérez, Ana Alberola Romano, Alberto Vazquez Blanquiño, Lucía Guillén-Zafra, Javier Martínez de Victoria-Carazo. Hospital Universitario de Bellvitge (Hospitalet de Llobregat) Arkaitz Imaz, Camila Soledad Piatti, Juan Manuel Tiraboschi, María Saumoy, Analuz Fernandez, Jaime Vega Costa, Daniel Medina Gamito. Hospital Universitario de Canarias (San Cristóbal de la Laguna) María Remedios Alemán, Nereyda Tosco-García, Ana López Lirola, Dácil García, Beatriz Castro, María del Mar Alonso, Ricardo Pelazas, María Inmaculada Hernández, Lucia RomeroAcevedo, Abraham Bethencourt-Padilla, Daniel Rodríguez-Díaz, Selene Nuñez Gaspar. Hospital Universitario de La Princesa (Madrid) Ignacio de los Santos, Isabel Belmonte Martín de

Santa Olalla, Lucio García-Fraile, Enrique Martín-Gayo, Ángela Gutiérrez, Carmen Sáez, Ana Barrios Blandino, Azucena Bautista, Marianela Ciudad, María Aguilera García, Violeta Sampériz Rubio, Javier Pérez Serrano, Claudia Beatriz Pérez González. Hospital Universitario Infanta Sofía (San Sebastián de los Reyes) Inés Suarez-García, Eduardo Malmierca, Patricia González-Ruano, Mª Pilar Ruiz, Luz Balsalobre, Rebeca Fuerte Martínez, Daniel Marcos Mencía Hospital Universitario La Paz/IdiPAZ (Madrid) Juan González-García, José Ignacio Bernardino, Ana Delgado-Hierro, José Ramón Arribas, Víctor Arribas, Juan Miguel Castro, Iker Falces, Alicia González-Baeza, María Luz MartínCarbonero, Rafael Micán, Rocío Montejano, María Luisa Montes, Berta Rodés Soldevila, Carmen Busca, Joanna Cano-Smith, Rosa de Miguel, María del Mar Arcos-Rueda, Alejandro de Gea-Grela, Alejandro Díez-Vidal, María Jesús Roldán-Cabrales, Carlos Oñoro-López, Jara Llenas-García, David Sánchez-Soler. Hospital Universitario Marqués de Valdecilla (Santander) Francisco Arnaiz de las Revillas Almajano, M Carmen Fariñas Álvarez, Claudia González Rico, Noelia Ruiz Alonso, Carlos Armiñanzas Castillo, Manuel Gutiérrez Cuadra, Raúl Parra Fariñas, Paula Runza Buznego, Aitziber Illaro Uranga. Hospital Universitario Príncipe de Asturias (Alcalá de Henares) José Sanz, Cristina Hernández-Gutiérrez, María Novella-Mena, Rafael Peñalver Cifuentes. Hospital Universitario Ramón y Cajal (Madrid) Santiago Moreno, Santos del Campo, José Luis Casado, Fernando Dronda, Ana Moreno, María Jesús Pérez-Elías, Sergio Serrano-Villar, María Jesús Vivancos-Gallego, Javier Martínez-Sanz, Alejandro Vallejo Tiller, José Antonio Pérez-Molina, José Manuel Hermida, Erick De La Torre Tarazona, Elena Moreno del Olmo, Laura Martín Pedraza, Claudio Díaz García, Jorge Díaz Álvarez, Alejandro G. García-Ruiz de Morales, Sergio Calderón Vicente, Roser Navarro Soler, Sara Saiz-Baggetto, Ana del Amo-de Palacios, Laura Luna, Sara Martín Colmenarejo, Cristina Chica. Hospital Universitario Severo Ochoa (Leganés) Rafael Rodríguez-Rosado Martinez-Echevarría. Hospital Universitario Son Espases (Palma de Mallorca) Antoni A. Campins, Antonio Vanrell, Melchor Riera, María Peñaranda, Mª Angels Ribas, Mercedes Garcia-Gasalla, Francisco J Fanjul, Javier Murillas-Angoiti, Luisa Martin-Pena, Francisca Artigues, Sophia Pinecki, Alfredo Manuel Pinheiro, Adrián Ferre. Hospital Universitario Virgen de la Arrixaca (El Palmar) Carlos Galera, Marian Fernández, Helena Albendin, Antonia Castillo, Asunción Iborra, Antonio Moreno, María Angustias Merlos, Almudena Ortuño. Hospital Universitario Virgen de la Macarena (Sevilla) Jorge Sánchez Villegas, Virginia Palomo Jiménez, Aurora Alemán Rodríguez, Lola Cubero Aranda. Hospital Universitario Virgen de la Victoria (Málaga) Jesús Santos, María López-Jódar, Cristina Gómez-Ayerbe, Isabel Viciana, Rosario Palacios. Hospital Universitario Virgen de Valme (Sevilla) Juan Macías Sánchez, Pilar Rincón, Luis Miguel Real, Margarita Pérez García. Hospital Universitario Virgen del Rocío (Sevilla) Nuria Espinosa, Silvia Llaves-Flores, Inmaculada Rivas Jeremías, Cristina Roca-Oporto, Marta Herreros-Romero, César Sotomayor de la Piedra, Manuel Francisco Liroa, Jesús Fernández Plaza. Hospital Universitario y Politécnico de La Fe (Valencia) Marta Montero-Alonso, Jennifer Sánchez-Guevara, María Tasias-Pitarch, Eva CalabuigMuñoz, Miguel Salavert-Lletí, Juan Fernández-Navarro, Rosa Blanes-Hernández Servicio de Enfermedades Infecciosas. Hospital Universitario Donostia. Instituto de Investigación Sanitaria BioGipuzkoa (Donostia-San Sebastián) José Antonio Iribarren, Xabier Kortajarena, Claudia Nevado Pavón, Xabier Camino, Miguel Ángel Goenaga, M Jesús Bustinduy, Harkaitz Azkune, Maialen Ibarguren, Ignacio ÁlvarezRodriguez, Leire Gil-Alonso,

Francisco Carmona-Torre, Ana Bayona Carlos, Maialen Lekuona Sanz, Leire Balerdi Sarasola, Ander Goyache Moreno.
